# Manual, Computer-Assisted, and Fully Automated Measurement of Lumbar Intervertebral Motion: Repeatability and Agreement

**DOI:** 10.64898/2026.12.11.26370250

**Authors:** Adam M. Pearson, John A. Hipp, Seth C. Coomer, Trevor F. Grieco

**Affiliations:** Department of Orthopaedic Surgery, Dartmouth-Hitchcock Medical Center, Lebanon, NH, USA; 2Medical Metrics, Houston, TX, USA

**Author notes:** **Corresponding author:** John A. Hipp, PhD, 1632 Summit Lake Shore Rd NW, Olympia, WA 98502, USA.

**Keywords:** lumbar spine, degenerative spondylolisthesis, intervertebral motion, instability, flexion-extension radiographs, manual measurement, computer-assisted measurement, artificial intelligence, reliability

## Abstract

**Study Design.:** Retrospective reliability and agreement study of blinded, duplicate-read flexion-extension radiographs from the Spine Patient Outcomes Research Trial (SPORT) degenerative spondylolisthesis cohort.

**Objective.:** Characterize repeatability and agreement to support the development and evaluation of automated spine radiograph analysis.

**Summary of Background Data.:** Intervertebral rotation and translation on flexion-extension radiographs inform the diagnosis of instability and the choice between decompression alone and fusion. Instability thresholds were originally developed for manual measurement, which has large error relative to the thresholds. Manual, computer-assisted, and automated measurement have not been compared on identical images.

**Methods.:** Thirty lumbar flexion-extension studies, each replicated into three randomized image sets, were measured twice by each of three orthopedic residents (manual) and three trained analysts (Quantitative Motion Analysis, QMA). The same images were then analyzed with a fully automated pipeline cleared by the FDA (SpineCAMP). Intra- and inter-observer intraclass correlation coefficients (ICC), and agreement statistics were calculated.

**Results.:** The automated software reported measurements for 25 of 30 examinations (83.3%). Across observers/image sets, rotation ICC(A,1) values ranged from 0.57–0.75 for residents, 0.91–0.98 for QMA, and 0.99990–0.99994 for SpineCAMP; repeatability coefficients ranged from 5.70°–7.17°, 1.33°–2.76°, and 0.069°–0.092°, respectively. For one image set, SpineCAMP-minus-QMA limits of agreement were −1.71° to 1.60° for rotation and −0.76 to 0.44 nominal mm for translation.

**Conclusion.:** On historical radiographs, there was minimal variation in fully automated measurements across perturbed image copies and agreement with QMA. Resident measurements showed greater repeat variability. These results provide a benchmark for automated measurement; independent physical accuracy, acquisition reproducibility, and clinical decision utility require further evaluation.

## Introduction

Sagittal-plane intervertebral rotation and translation measured from flexion-extension radiographs remain a routine input to the diagnosis of lumbar instability and to surgical decision-making in degenerative spondylolisthesis, including the choice between decompression alone and decompression with fusion.(1–4) Manual measurement error has long been recognized as large relative to these thresholds.(5, 6)

Pearson et al. addressed this problem by comparing digitized manual measurement with validated, computer-assisted Quantitative Motion Analysis (QMA) (7, 8) on 30 flexion-extension studies from the Spine Patient Outcomes Research Trial (SPORT) degenerative spondylolisthesis cohort, read by three orthopedic residents and three trained analysts.(9) QMA was substantially more reliable for rotation, AP translation, and disc-height change. A subsequent letter questioned the statistical presentation, including the use of confidence intervals for the mean where limits for individual measurements were needed, and the interpretation of kappa when instability is uncommon.(10)

Since then, a fully automated, artificial-intelligence-based pipeline (SpineCAMP) has been cleared by the United States Food and Drug Administration and validated against QMA as a reference device.(11) Automated measurements have been used to characterize instability and to identify preoperative radiographic metrics associated with surgical outcome.(12–14) Automation removes the trained analyst from the workflow, the step that has kept computer-assisted measurement out of routine point-of-care use.

No study has compared manual, computer-assisted, and fully automated measurement on the same radiographs under blinded, repeated-measurement conditions. The Pearson dataset is uniquely suited to this purpose because the original images and every individual reading were retained. The age of the images is a strength: older digitized radiographs are a demanding test of automated analysis, and the clinical thresholds against which measurement error must be judged have not changed.

We therefore tested the hypothesis that fully automated measurement matches or exceeds the reliability of computer-assisted measurement and exceeds that of manual measurement.

## Materials and Methods

### Study design and ethics

This was a retrospective reliability and agreement study that re-used the de-identified radiographs and individual readings from Pearson et al.(9) and added fully automated measurements of the same images. The Dartmouth Health Institutional Review Board determined that the analysis was not research involving human subjects as defined by DHHS and FDA regulations (STUDY02002770, February 11, 2025). Reporting follows the Guidelines for Reporting Reliability and Agreement Studies.(15)

### Images and original readings

The image set and reading protocol have been described.(9) Briefly, 30 lumbar flexion-extension studies were selected at random from the SPORT degenerative spondylolisthesis cohort.(16) Each of the 30 studies appeared twice in each of three randomized image sets, so that every study was analyzed six times; random pixels and image borders were changed in the replicates to prevent automated methods from analyzing exact copies. Each image set was assigned a random image ID and analyzed independently by one of three orthopedic residents using a digitized manual technique (ImageJ 1.37, National Institutes of Health, Bethesda, MD, after training) and by one of three trained analysts using QMA (Medical Metrics, Houston, TX). For each of five levels (L1-L2 through L5-S1), sagittal rotation, AP translation, and anterior and posterior disc-height change between flexion and extension were recorded. The resident readings were recovered from the original 2006 spreadsheet. Translation and disc-height values had originally been recorded as fractions of the AP length of the L5 superior endplate. Prior to analysis, they were converted to millimeters by multiplying by 35 mm, as in the original report. (9)

### Automated measurement

All original images were analyzed with SpineCAMP (version 1.5.1, Medical Metrics, Houston, TX), a fully automated, FDA-cleared pipeline that locates the vertebral bodies and vertebral corners on each radiograph, registers each vertebra between flexion and extension, and reports intervertebral rotation, AP translation, and anterior and posterior disc-height change using the same definitions and formulae as in QMA. Translation is reported as an absolute value for all methods. The images from this study were not used in training or validation of the SpineCAMP pipeline. All image copies that the QMA analysts had analyzed were analyzed with SpineCAMP, and its outputs were organized in the same observer-by-copy structure so that identical reliability statistics could be computed. The pipeline ran without manual intervention and no output was edited. However, SpineCAMP rejects images that it cannot reliably assess, using anomaly detection and pre-defined algorithms. Only those cases with results reported by SpineCAMP were compared across the three types of measurements. SpineCAMP is deterministic, so its variation between the two copies of a study reflects only its response to the minor pixel changes in the images. Its stability is assessed using inter-observer reliability and repeatability across image sets.

### Use of artificial intelligence tools

SpineCAMP was the device under evaluation and was used only to generate measurements. A large language model (GPT-6.1 Sol High, Dec 2026) was used to help write code to perform the data analysis. After independently writing the first draft, language models were used to suggest revisions to sections of the Methods, Results, and Discussion, the tables, and the appendix; the authors reviewed and edited all of it. The authors take responsibility for all content.

### Data handling

The primary analysis retained all recorded measurements, including extreme resident values. A single resident posterior disc-height change of 102.137 mm was judged likely a recording error, but lacking verification, sensitivity to removal of this point was assessed. In addition, we assessed sensitivity to exclusion of an entire reading if rotation exceeded 40°, AP translation exceeded 10 nominal mm, or either disc-height change exceeded 15 nominal mm. The latter rule excluded nine resident readings. These rules were used to assess sensitivity to extreme values and were not validated physiological cutoffs or source-verified corrections (Table S4).

### Reliability and agreement statistics

Reliability was assessed using intraclass correlation coefficients derived from a two-way mixed-effects, absolute-agreement, single-measurement model [ICC(A,1)], conditional on the observers studied. Intra-observer ICCs were calculated separately for each observer using paired repeat readings. Inter-observer ICCs were calculated separately for each reading occasion across the three observers.(17)

For SpineCAMP, corresponding calculations characterized the stability of automated measurements across perturbed image copies and image sets, rather than variability between human observers. Within-observer repeatability was evaluated from the difference between the second and first readings of each motion segment. Repeat bias was the mean paired difference, and the standard error of measurement was calculated as the standard deviation of paired differences divided by √2. The repeatability coefficient was 1.96 times the standard deviation of paired differences, equivalent to 1.96 × √2 × SEM. Repeat limits of agreement were calculated as repeat bias ± the repeatability coefficient, distinguishing systematic differences between readings from random repeat variation.

Agreement with QMA was evaluated using the mean of all available QMA readings for each motion segment as the measurement reference. Individual-reading analyses were performed separately for each observer and reading occasion. Additional analyses compared each method’s mean of available readings at each level with the QMA reference. For comparisons of individual QMA readings, both readings from the evaluated analyst were excluded from the reference, which was calculated by averaging the other analysts’ within-analyst repeat means. Agreement was summarized using ICC(A,1), mean absolute difference, mean signed difference (bias), and Gaussian 95% limits of agreement, calculated as bias ± 1.96 times the standard deviation of differences. Empirical percentile limits and absolute-error summaries were also calculated. QMA was treated as the measurement reference, without assuming that its measurements represented error-free physical truth.

Difference plots displayed the evaluated reading minus the QMA reference against the QMA reference value, with identical Y-axis scales for paired resident and SpineCAMP panels. Gaussian limits were interpreted under the assumptions of approximately normal differences and constant error variance across measurement magnitudes.

All comparisons were restricted to the 25 cases reported by the clinical SpineCAMP version. Each statistic used observations complete for that comparison; missing measurements were not imputed. Confidence intervals for primary analyses were estimated using 2,000 percentile bootstrap resamples at the case level, retaining all motion segments and repeat readings within each sampled case. Intervals were reported when at least 90% of bootstrap estimates were finite.

## Results

### Available measurements

The clinical SpineCAMP version returned measurements for 25 of the 30 examinations (83.3%). The five examinations without a clinical SpineCAMP report were excluded from all method comparisons. The retained cases comprised 125 expected motion segments. Residents contributed 721 readings per metric, QMA 724, and SpineCAMP 726 (Table 1). Resident and QMA measurements were available for at least one reading at 122 levels, and SpineCAMP measurements were available at 121 levels. SpineCAMP and QMA measurements were both available at 118 levels spanning all 25 cases. All available recorded measurements were retained in the primary analysis.

**Table 1.** Availability of measurements in the 25 retained cases.

| **Method** | **Valid readings per metric / 750** | **Levels with ≥1 reading / 125** | **Levels with all 6 readings / 125** |
|---|---|---|---|
| Residents | 721 | 122 | 113 |
| QMA | 724 | 122 | 117 |
| SpineCAMP | 726 | 121 | 121 |

Each reading contains rotation, AP translation, and anterior and posterior disc-height changes. All four metrics have identical primary reading counts. The denominator of 750 is 25 cases × 5 levels × 3 observers/image sets × 2 reading trials. Missing levels and readings were not imputed.

### Repeatability and inter-observer agreement

Across the three residents, rotation ICC(A,1) values ranged from 0.565 to 0.747, with repeatability coefficients of 5.70°–7.17°. Corresponding QMA values were 0.905–0.977 and 1.33°–2.76°. Across the three SpineCAMP image sets, rotation ICCs ranged from 0.99990 to 0.99994, with repeatability coefficients of 0.069°–0.092° (Table 2 and Figure 1). For the linear measurements, resident ICCs ranged from 0.013 to 0.512, QMA ICCs from 0.629 to 0.920, and SpineCAMP ICCs from 0.99919 to 0.99979. Inter-observer rotation ICCs were 0.485–0.509 for residents and 0.925–0.939 for QMA; agreement across SpineCAMP image sets was 0.99990–0.99993. Observer-specific estimates, repeat biases, and confidence intervals are provided in Tables S1 and S2. Agreement analyses were performed separately for each of the six observer/image-set-by-reading-occasion combinations. Figures 2 and S1 display the first observer/image set and first reading occasion (CD1/Trial1), providing one evaluated reading per motion segment and avoiding superposition of correlated repeat measurements. Results for all six combinations are provided in Tables S3a–d; repeated readings also contributed to the repeatability and inter-observer analyses. Figures 2 and S1 use identical observations and agreement limits, differing only in the horizontal coordinate.

**Figure 1:**
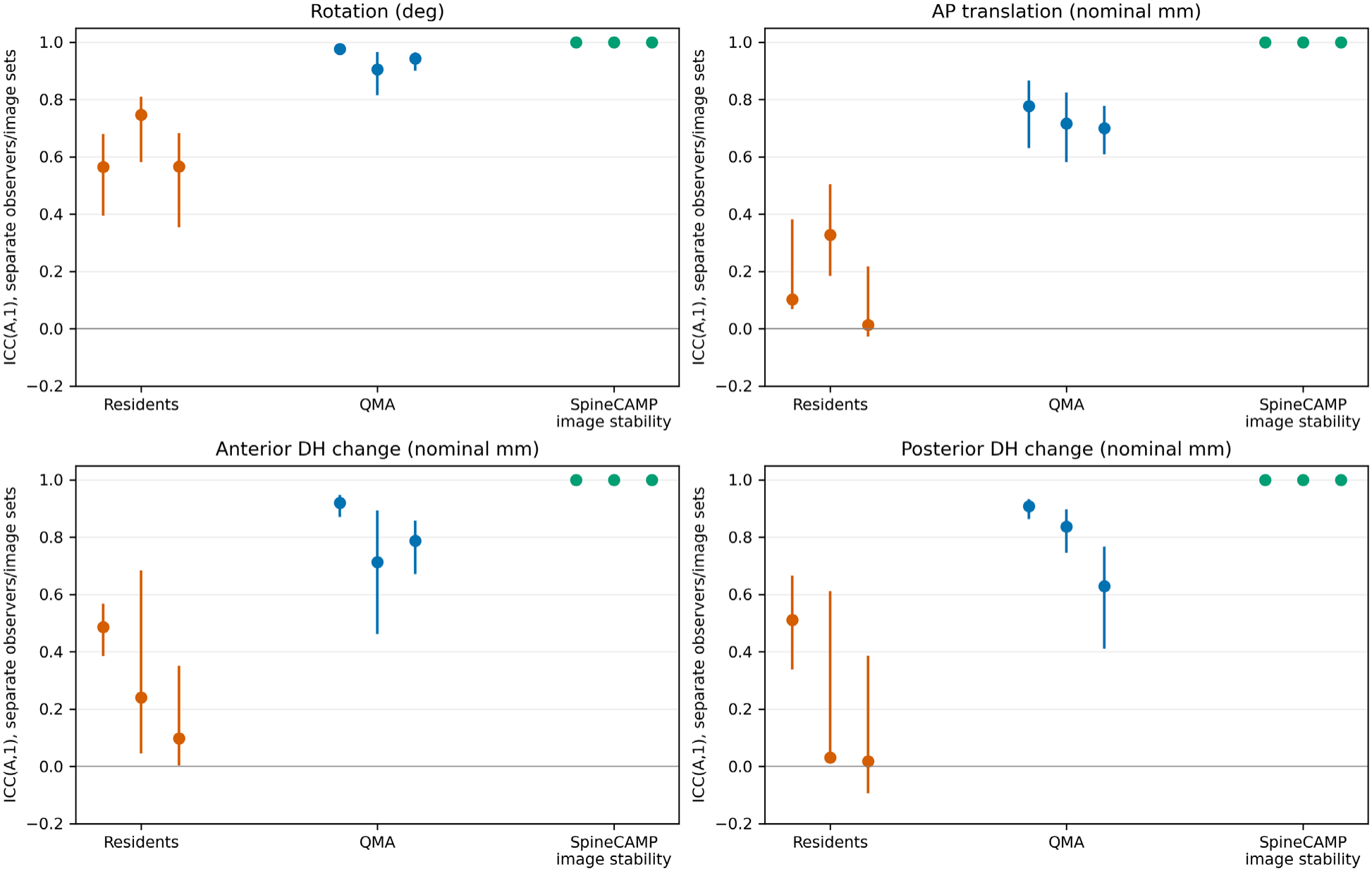
Intraclass correlation data for the three measurement methods, the three readers/image sets, and the four intervertebral motion metrics. The error bars show the 95% bootstrap confidence limits. The results for the three residents, the three QMA analysts, and the three SpineCAMP analyses are shown. ICC(A,1), two-way mixed-effects, absolute-agreement, single-measurement intraclass correlation coefficient; DH, Disc Height. All linear measurements are in nominal millimeters, using the calibration and normalization described in Methods.

**Figure 2:**
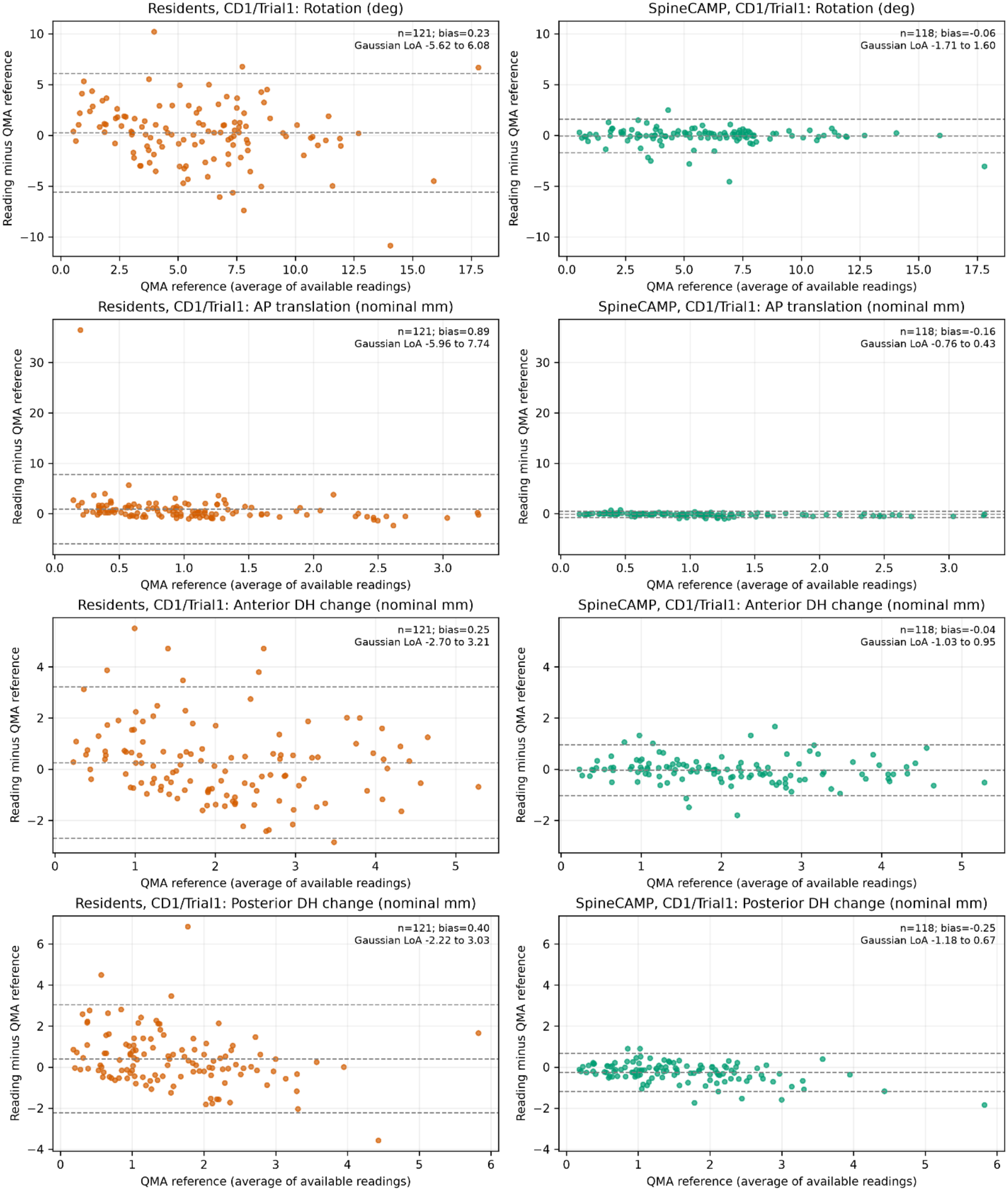
Difference between residents and SpineCAMP readings, relative to QMA as the reference measurement, using data from CD 1 and trial 1. The middle dotted line shows the bias, and the upper and lower dotted lines show the limits of agreement. DH, Disc Height. All linear measurements are in nominal millimeters, using the calibration and normalization described in Methods. CD1/Trial1 is shown to illustrate individual-reading agreement without overlaying repeated observations. Agreement results for all six observer/image-set-by-occasion combinations are reported in Tables S3a–d.

**Table 2.**
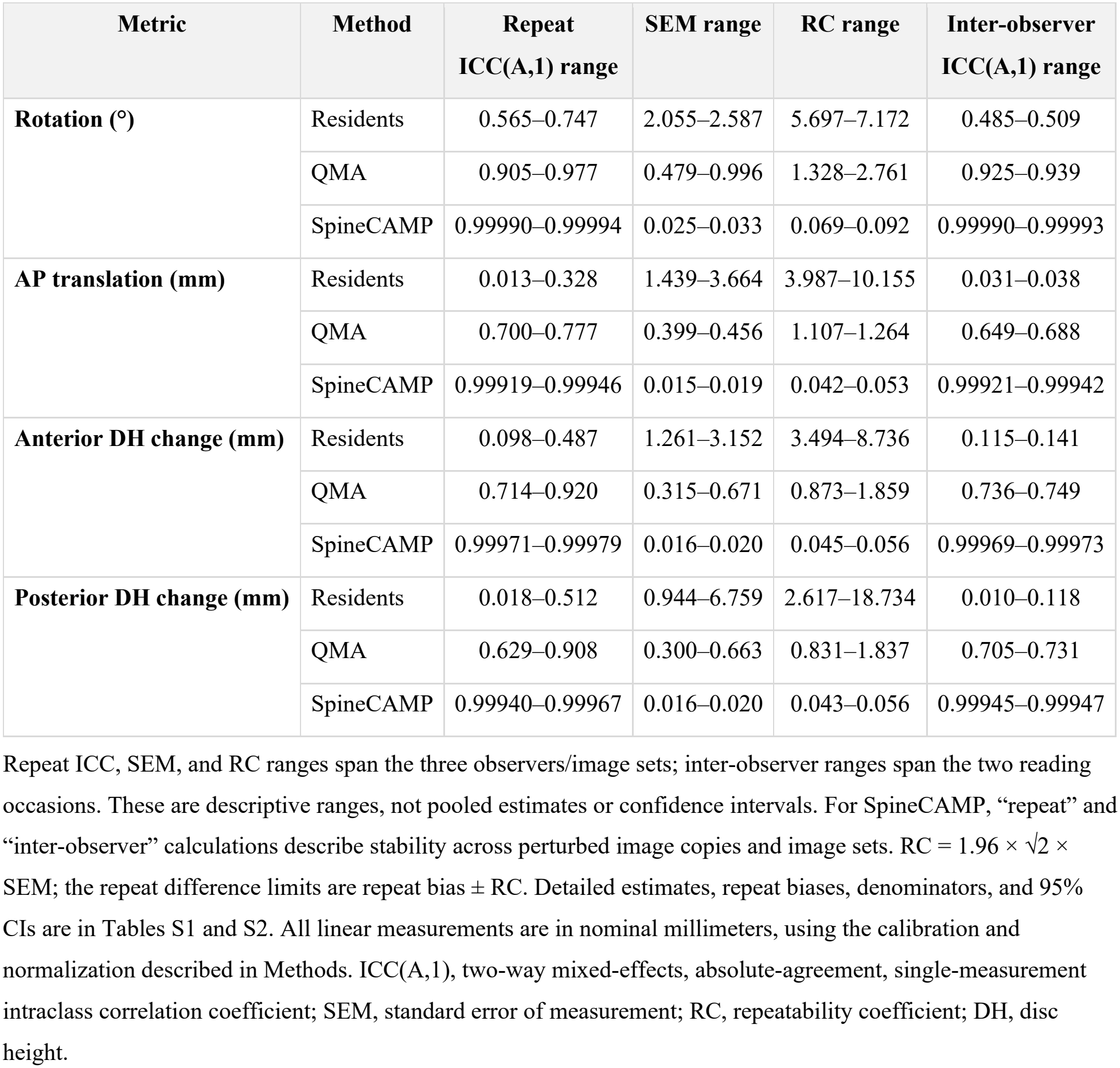
Repeatability and inter-observer agreement.

### Agreement with the QMA reference

For level-mean measurements, SpineCAMP agreement with QMA yielded ICC(A,1) values of 0.967 for rotation, 0.874 for AP translation, 0.906 for anterior disc-height change, and 0.832 for posterior disc-height change (Table 3). Mean absolute differences were 0.483°, 0.255 mm, 0.352 mm, and 0.383 mm, respectively. Mean signed differences were −0.059°, −0.163 mm, −0.040 mm, and −0.255 mm. The rotation limits of agreement were −1.711° to 1.593°, and the translation limits were −0.761 to 0.436 mm. Resident level-mean agreement with QMA yielded ICCs of 0.852 for rotation, 0.041 for translation, 0.528 for anterior disc-height change, and 0.282 for posterior disc-height change.

**Table 3.**
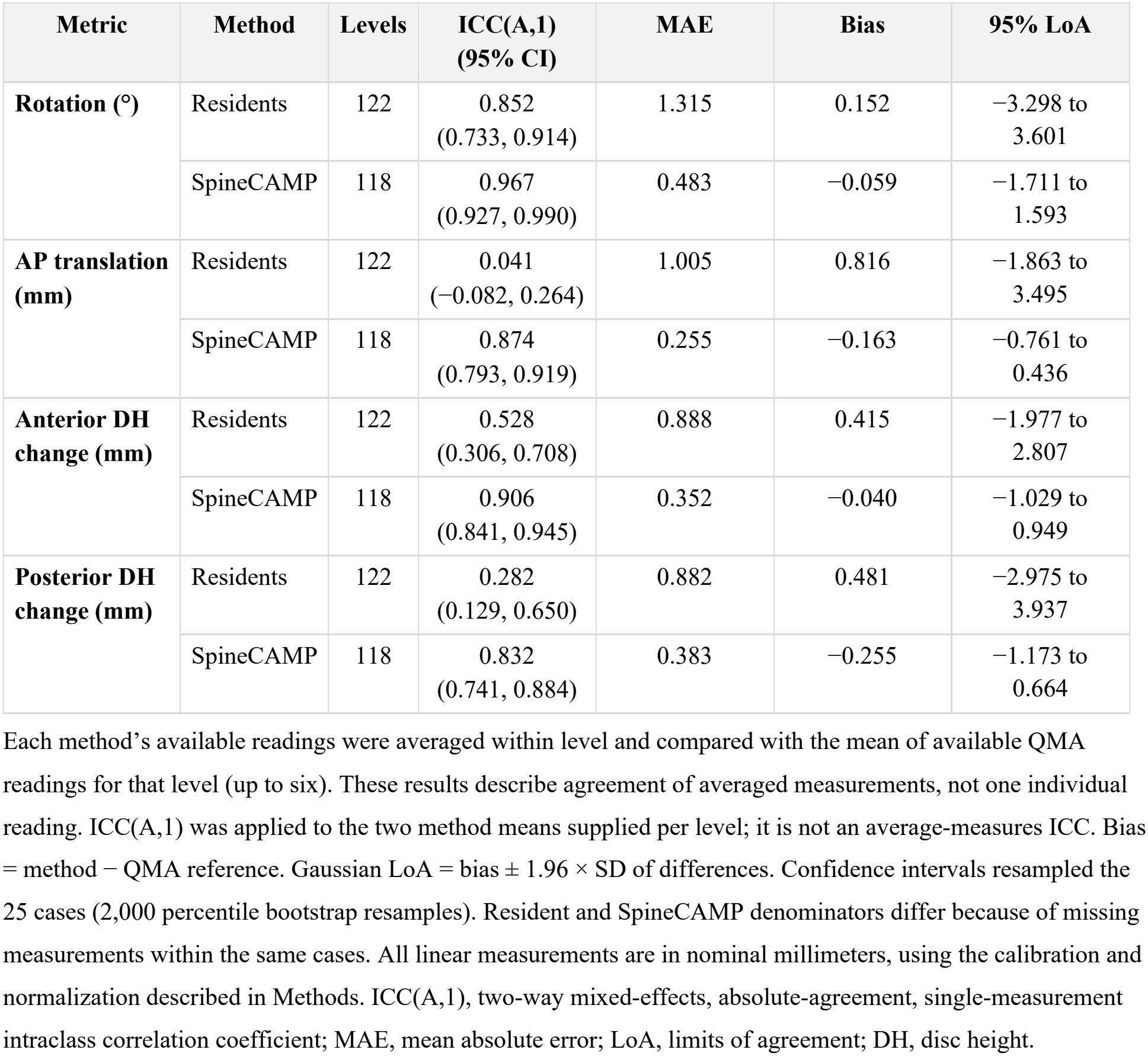
Agreement of level-mean measurements with the QMA reference.

### Agreement of individual readings

Across the six observer-by-reading-occasion strata, rotation mean absolute differences from the respective QMA reference ranged from 1.666° to 2.636° for residents, 0.579° to 0.807° for individual QMA readings, and 0.481° to 0.487° for SpineCAMP. The first observer/image set and first reading occasion, corresponding to Figure 2, are shown in Table 4. In this fixed first-reading comparison, rotation limits of agreement were −5.620° to 6.082° for residents and −1.710° to 1.596° for SpineCAMP. Translation limits were −5.963 to 7.736 mm and −0.756 to 0.435 mm, respectively. Individual QMA readings were compared with a reference excluding both readings of the evaluated analyst. All six strata are provided in Table S3a–d. Bland-Altman plots using the mean of QMA and the assessed measurement are provided in Figure S1.

**Table 4.** Agreement of individual readings in the first observer/image set and first reading occasion.

| **Metric** | **Method** | **Levels** | **ICC(A,1) (95% CI)** | **MAE** | **Bias** | **95% LoA** |
|---|---|---|---|---|---|---|
| **Rotation (°)** | Residents | 121 | 0.662 (0.528, 0.752) | 2.189 | 0.231 | −5.620 to 6.082 |
|  | QMA | 121 | 0.964 (0.924, 0.982) | 0.585 | 0.015 | −1.660 to 1.689 |
|  | SpineCAMP | 118 | 0.967 (0.928, 0.989) | 0.483 | −0.057 | −1.710 to 1.596 |
| **AP translation (mm)** | Residents | 121 | −0.012 (−0.038, 0.269) | 1.279 | 0.886 | −5.963 to 7.736 |
|  | QMA | 121 | 0.832 (0.745, 0.883) | 0.340 | 0.038 | −0.802 to 0.877 |
|  | SpineCAMP | 118 | 0.874 (0.788, 0.917) | 0.256 | −0.161 | −0.756 to 0.435 |
| **Anterior DH change (mm)** | Residents | 121 | 0.442 (0.262, 0.591) | 1.141 | 0.252 | −2.700 to 3.205 |
|  | QMA | 121 | 0.830 (0.696, 0.912) | 0.484 | −0.267 | −1.506 to 0.972 |
|  | SpineCAMP | 118 | 0.907 (0.846, 0.947) | 0.353 | −0.039 | −1.026 to 0.949 |
| **Posterior DH change (mm)** | Residents | 121 | 0.364 (0.170, 0.593) | 0.968 | 0.403 | −2.224 to 3.031 |
|  | QMA | 121 | 0.834 (0.732, 0.901) | 0.385 | 0.133 | −0.869 to 1.135 |
|  | SpineCAMP | 118 | 0.831 (0.739, 0.880) | 0.386 | −0.254 | −1.178 to 0.669 |

CD1/Trial1 is the fixed first-reading stratum illustrated in Figure 2. It does not pool or average observers or reading occasions, and was not selected as an estimate of all observers. All six strata are in Table S3. Residents and SpineCAMP use the full available-reading QMA mean as reference. For individual QMA readings, both repeats from the evaluated analyst were excluded; the other analysts’ within-analyst means were averaged equally. These references differ in precision. Bias = evaluated reading − its reference. All linear measurements are in nominal millimeters, using the calibration and normalization described in Methods. ICC(A,1), two-way mixed-effects, absolute-agreement, single-measurement intraclass correlation coefficient; MAE, mean absolute error; LoA, limits of agreement; DH, disc height.

### Sensitivity analyses

Removing the single resident posterior disc-height change of 102.137 mm increased the resident level-mean posterior disc-height ICC from 0.282 to 0.495 and reduced the mean absolute difference from 0.882 to 0.756 mm. The stricter sensitivity analysis excluded nine resident reading records and yielded translation and posterior disc-height ICCs of 0.199 and 0.627, respectively. QMA and SpineCAMP point estimates were unchanged by these exclusions (Table S4). No additional cases were excluded in either sensitivity analysis.

## Discussion

### Principal findings

Measured on identical radiographs under blinded, repeated conditions, resident measurements showed greater repeat variability than QMA measurements. SpineCAMP measurements varied minimally across perturbed image copies and showed agreement with the QMA reference.

### Clinical relevance of measurement error: a thought experiment

Measurement expertise in most spine clinics is unvalidated, but might not differ substantially from that of well-trained residents in this study. Given that most manual clinical measurements are unvalidated, a validated and fully automated pipeline could provide reliable quantitative motion assessment if this is considered valuable at the point of care.

The clinical relevance of measurement error depends on the intended interpretation and proximity to an interpretive boundary. Consider an L4–L5 translation of 4.5 mm measured as 3.0 mm. If translation greater than 4 mm is classified as abnormal, an abnormal translation would be missed. Both values, however, lie within an asymptomatic reference band (Figure 3). (18)

**Figure 3.**
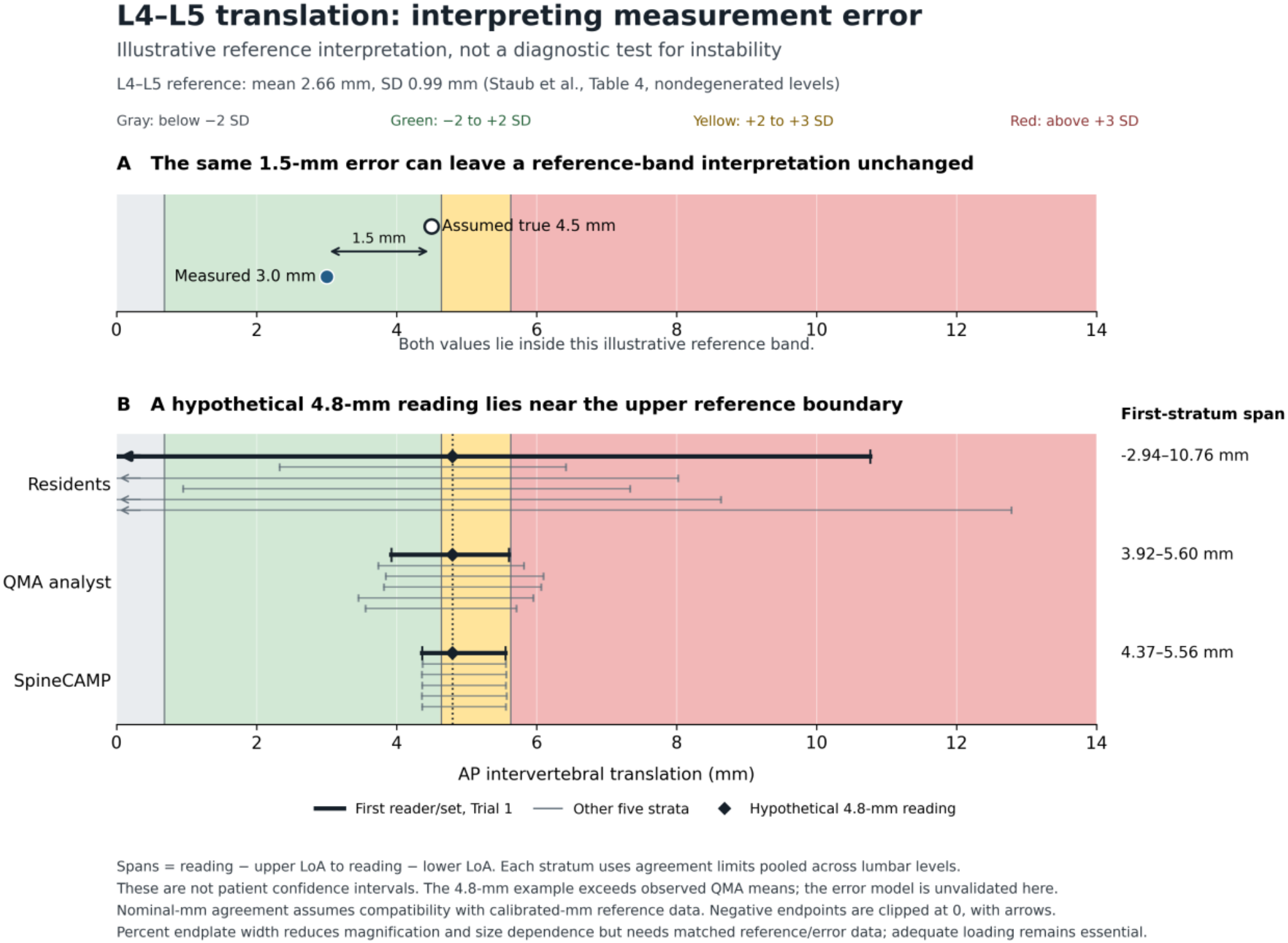
L4–L5 translation relative to illustrative reference bands. (A) A hypothetical 1.5-mm undermeasurement, from 4.5 to 3.0 mm, leaves central-band membership unchanged. (B) Each method is assigned a hypothetical 4.8-mm reading. Spans equal reading − upper LoA to reading − lower LoA. LoA are mean method-minus-reference difference ±1.96 SD of differences, using the as-recorded, available-reading, single-reading translation analysis. Bold lines show CD1/Trial1; thin lines show the other five strata. Residents and SpineCAMP use available-reading QMA means; QMA self-comparisons exclude both repeats of the evaluated analyst. The L4–L5 reference mean and SD are 2.66 and 0.99 mm (Staub et al., Table 4, nondegenerated levels(18)). Colors describe statistical reference bands, not disease probability. Reference bands use ±2 SD rather than ±1.96 SD. Negative mathematical endpoints are clipped at zero for display, with arrows; this does not validate an interval model for nonnegative magnitudes. Applying pooled nominal-mm agreement to calibrated-mm reference data assumes compatible scales and extrapolates beyond observed QMA means. Valid interpretation depends on accurately estimating applicable measurement error; spans are not patient confidence intervals. Gaussian limits can be sensitive to skewness and extreme observations; sampling uncertainty in the limits and reference boundaries is not shown. Percent endplate width reduces magnification and vertebral-size dependence but requires matching normalized reference and error data.

Staub et al. reported L4–L5 translation with a mean of 2.66 mm and an SD of 0.99 mm in non-degenerated levels. That mean ±2 SD gives a green reference band of 0.68–4.64 mm; yellow extends to +3 SD (5.63 mm), and red lies above that (Figure 3). These are statistical descriptors, not validated diagnostic thresholds. Mean ±1.96 SD approximates a central 95% reference interval under a Gaussian distribution, distinct from a confidence interval for the mean.

Subtracting the method-minus-reference agreement limits from a hypothetical 4.8-mm reading gives illustrative spans on the QMA-reference scale. For a hypothetical 4.8-mm reading (Figure 3B), first-reader/first-occasion agreement limits were −2.94 to 10.76 mm for residents, 3.92 to 5.60 mm for a QMA analyst, and 4.37 to 5.56 mm for SpineCAMP. The resident span crosses all three upper-reference bands; the QMA and SpineCAMP spans cross the green–yellow boundary. All six strata are shown. Negative endpoints are not physical translation magnitudes; arrows mark display truncation at zero, exposing a limitation of the Gaussian model. Note that the maximum observed QMA level-mean translation was approximately 3.28 nominal mm, and this is below the hypothetical 4.8 mm in this example.

Interpretation depends on accurately characterizing measurement error, including bias, random variation, calibration, and dependence on level or motion magnitude. Our estimates use nominal millimeters; Staub used calibrated millimeters. Assessing our estimates against Staub et al. ’s reference data assumes compatible scales and translation definitions. Expressing translation as percent endplate width (100 × translation/endplate width) can minimize radiographic magnification dependence and account for differences in vertebral size.(14, 18) A shared magnification factor cancels when numerator and denominator use compatible image scales. Normalization does not eliminate landmark, projection, or registration errors. Reference values and error estimates must use matching normalized units and endplate definitions.

Accurate measurement cannot compensate for inadequate examination loading. Patient effort and positioning influence observed motion. (19–21) A value within the reference band cannot exclude mechanical insufficiency if the passive intervertebral motion restraints (e.g. disc, ligaments) were inadequately stressed; a value above it does not alone establish clinically consequential instability. This framework illustrates continuous-measurement interpretation rather than predicting treatment benefit.

### Limitations

QMA, rather than an independent physical gold standard, served as the reference for SpineCAMP. This is appropriate given QMA’s sub-degree and sub-millimeter accuracy in vitro(7, 8) and its role as the SpineCAMP measurement reference(11), but any error shared by the two methods would not be detected. Agreement estimates are conditional on examinations reported by the clinical software. Exclusion of five examinations limits generalization to all submitted images and may select examinations that are easier to analyze. Within retained cases, missing measurements also produced different motion-segment denominators across comparisons.

The manual observers were residents (with study-specific training in using ImageJ to make measurements) rather than attending surgeons or radiologists, although the errors observed are consistent with earlier reports.(5, 6) Repeatability describes remeasurement of existing images and, for SpineCAMP, stability under the specified image perturbations. Agreement describes differences from an imperfect QMA reference. Neither assesses error shared by the methods, repeat acquisition, patient effort, or biological variability. No clinically acceptable agreement margin was prespecified, and the analysis does not establish diagnostic confidence for an individual patient. Finally, three of the four authors are employed by the developer of QMA and SpineCAMP. The original readings were generated and held independently at Dartmouth; the first author has no financial interest and had full access to the data.

## Conflicts of Interest and Source of Funding

Adam M. Pearson has no conflicts of interest to declare. John A. Hipp and Trevor F. Grieco receive a salary from, and own stock or stock options in, Medical Metrics, the developer of the QMA and SpineCAMP measurement methods evaluated in this study. Seth C. Coomer receives a salary from Medical Metrics. No external funding was received for this work.

## Institutional Review Board statement

The Dartmouth Health Institutional Review Board determined on February 11, 2025 that this retrospective analysis is not research involving human subjects as defined by DHHS and FDA regulations (STUDY02002770).

## Device status

The device evaluated (SpineCAMP; Medical Metrics, Houston, TX) is FDA-cleared for this indication (K231668).

## Acknowledgments

We gratefully acknowledge the work of the residents, analysts, and investigators on the original Pearson et al. study.

## Data Availability

The image set analyzed for this experiment requires IRB approval for specific use cases. The resident, QMA, and SpineCAMP intervertebral motion data are available on reasonable request.

## Supplemental Figure and Tables

**Figure S1:**
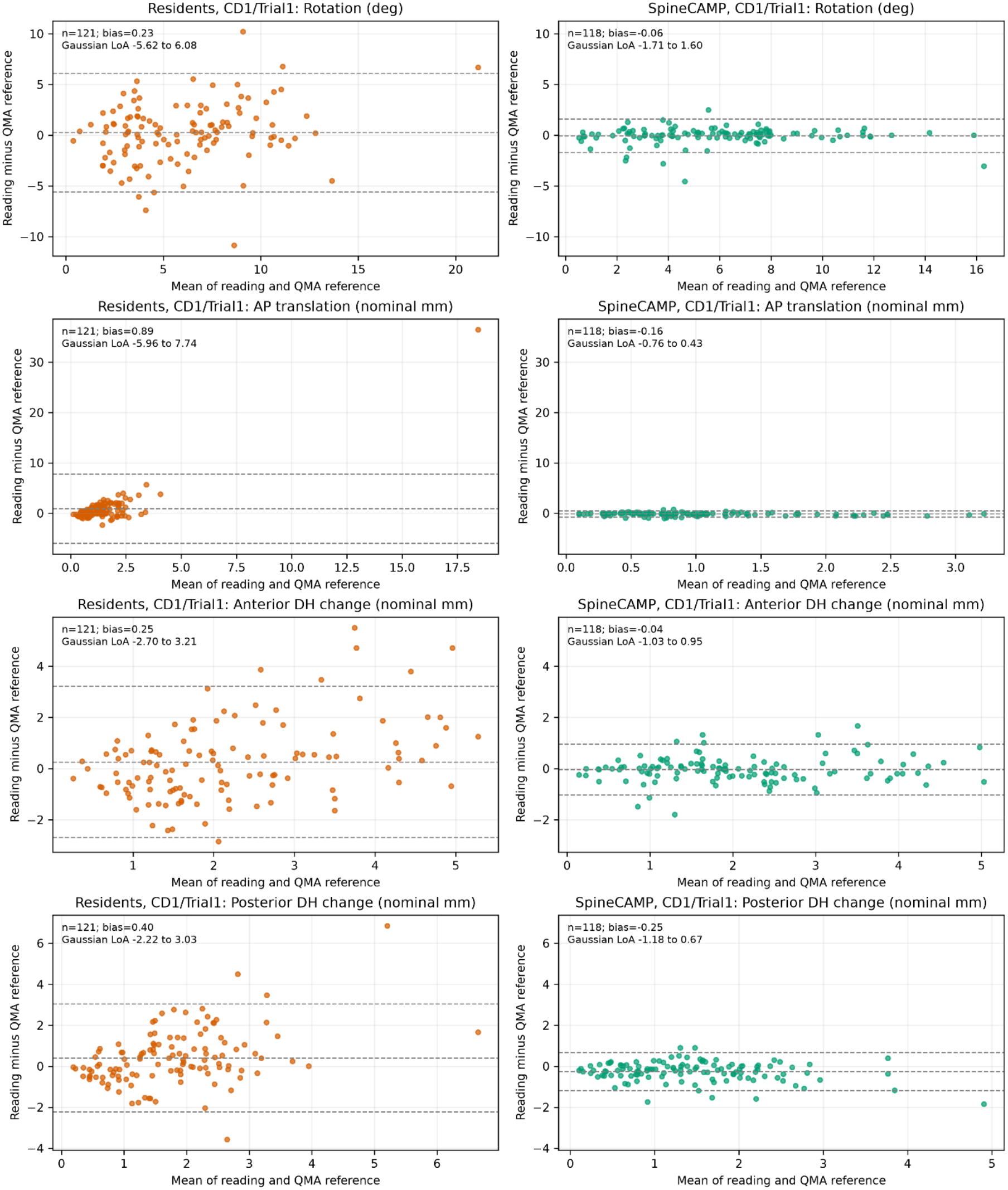
A conventional Bland-Altman plot where the X-axis uses the average of the QMA and resident or SpineCAMP measurement. Individual plots show difference between residents and QMA readings. This plot can be compared to Figure 2. DH, Disc Height. All linear measurements are in nominal millimeters, using the calibration and normalization described in Methods. CD 1/Trial 1 is shown to illustrate individual-reading agreement without overlaying repeated observations. Agreement results for all six observer/image-set-by-occasion combinations are reported in Tables S3a–d.

**Table S1a.** Within-observer repeatability: Rotation (°)

| **Method** | **Reader/set** | **n** | **ICC(A,1) (95% CI)** | **SEM (95% CI)** | **RC (95% CI)** | **Repeat bias** | **Repeat difference 95% LoA** |
|---|---|---|---|---|---|---|---|
| Residents | 1 | 121 | 0.565 (0.395, 0.680) | 2.420 (1.980, 2.852) | 6.709 (5.487, 7.906) | 0.992 | −5.717 to 7.701 |
| Residents | 2 | 120 | 0.747 (0.582, 0.809) | 2.055 (1.521, 2.622) | 5.697 (4.215, 7.266) | 0.538 | −5.159 to 6.235 |
| Residents | 3 | 115 | 0.566 (0.354, 0.683) | 2.587 (2.216, 2.952) | 7.172 (6.142, 8.181) | −0.264 | −7.436 to 6.908 |
| QMA | 1 | 121 | 0.977 (0.960, 0.987) | 0.479 (0.365, 0.578) | 1.328 (1.012, 1.602) | 0.049 | −1.279 to 1.377 |
| QMA | 2 | 121 | 0.905 (0.815, 0.966) | 0.996 (0.583, 1.362) | 2.761 (1.616, 3.776) | 0.192 | −2.569 to 2.953 |
| QMA | 3 | 118 | 0.943 (0.901, 0.965) | 0.816 (0.678, 0.946) | 2.261 (1.879, 2.621) | −0.080 | −2.342 to 2.181 |
| SpineCAMP | 1 | 121 | 0.99994 (0.99988, 0.99997) | 0.025 (0.018, 0.031) | 0.069 (0.049, 0.087) | −0.002 | −0.071 to 0.068 |
| SpineCAMP | 2 | 121 | 0.99990 (0.99972, 0.99998) | 0.032 (0.016, 0.049) | 0.089 (0.043, 0.137) | −0.002 | −0.092 to 0.087 |
| SpineCAMP | 3 | 121 | 0.99990 (0.99979, 0.99996) | 0.033 (0.023, 0.042) | 0.092 (0.063, 0.118) | 0.002 | −0.090 to 0.094 |

Each row is one observer/image set; n is the number of paired levels. Paired differences = second − first reading. SEM = SD of paired differences / √2; RC = 1.96 × SD of paired differences. The final column is repeat bias ± RC. SpineCAMP rows describe software stability under image perturbation. CIs use 2,000 case-level bootstrap resamples. All linear measurements are in nominal millimeters, using the calibration and normalization described in Methods. ICC(A,1), two-way mixed-effects, absolute-agreement, single-measurement intraclass correlation coefficient; SEM, standard error of measurement; RC, repeatability coefficient; LoA, limits of agreement; DH, disc height.

**Table S1b.** Within-observer repeatability: AP translation (mm)

| **Method** | **Reader/set** | **n** | **ICC(A,1) (95% CI)** | **SEM (95% CI)** | **RC (95% CI)** | **Repeat bias** | **Repeat difference 95% LoA** |
|---|---|---|---|---|---|---|---|
| Residents | 1 | 121 | 0.102 (0.068, 0.381) | 2.372 (0.814, 3.961) | 6.574 (2.257, 10.981) | −0.443 | −7.018 to 6.131 |
| Residents | 2 | 120 | 0.328 (0.184, 0.504) | 1.439 (1.001, 1.912) | 3.987 (2.774, 5.301) | −0.275 | −4.263 to 3.712 |
| Residents | 3 | 115 | 0.013 (−0.028, 0.217) | 3.664 (1.342, 5.906) | 10.155 (3.720, 16.370) | −0.192 | −10.347 to 9.963 |
| QMA | 1 | 121 | 0.777 (0.631, 0.866) | 0.399 (0.302, 0.504) | 1.107 (0.837, 1.398) | −0.015 | −1.122 to 1.092 |
| QMA | 2 | 121 | 0.716 (0.582, 0.824) | 0.431 (0.321, 0.528) | 1.195 (0.890, 1.464) | 0.030 | −1.165 to 1.225 |
| QMA | 3 | 118 | 0.700 (0.608, 0.777) | 0.456 (0.362, 0.548) | 1.264 (1.004, 1.520) | 0.071 | −1.193 to 1.335 |
| SpineCAMP | 1 | 121 | 0.99946 (0.99908, 0.99972) | 0.015 (0.011, 0.019) | 0.042 (0.031, 0.052) | −0.002 | −0.044 to 0.041 |
| SpineCAMP | 2 | 121 | 0.99931 (0.99838, 0.99974) | 0.017 (0.011, 0.024) | 0.048 (0.030, 0.066) | 0.001 | −0.048 to 0.049 |
| SpineCAMP | 3 | 121 | 0.99919 (0.99844, 0.99960) | 0.019 (0.014, 0.024) | 0.053 (0.039, 0.066) | 0.002 | −0.051 to 0.054 |

Each row is one observer/image set; n is the number of paired levels. Paired differences = second − first reading. SEM = SD of paired differences / √2; RC = 1.96 × SD of paired differences. The final column is repeat bias ± RC. SpineCAMP rows describe software stability under image perturbation. CIs use 2,000 case-level bootstrap resamples. All linear measurements are in nominal millimeters, using the calibration and normalization described in Methods. ICC(A,1), two-way mixed-effects, absolute-agreement, single-measurement intraclass correlation coefficient; SEM, standard error of measurement; RC, repeatability coefficient; LoA, limits of agreement; DH, disc height.

**Table S1c.** Within-observer repeatability: Anterior DH change (mm)

| **Method** | **Reader/set** | **n** | **ICC(A,1) (95% CI)** | **SEM (95% CI)** | **RC (95% CI)** | **Repeat bias** | **Repeat difference 95% LoA** |
|---|---|---|---|---|---|---|---|
| Residents | 1 | 121 | 0.487 (0.385, 0.568) | 1.261 (1.016, 1.492) | 3.494 (2.815, 4.136) | −0.069 | −3.563 to 3.425 |
| Residents | 2 | 120 | 0.240 (0.046, 0.684) | 2.038 (0.945, 3.188) | 5.648 (2.620, 8.836) | −0.187 | −5.835 to 5.461 |
| Residents | 3 | 115 | 0.098 (0.003, 0.351) | 3.152 (1.799, 4.613) | 8.736 (4.987, 12.785) | −0.307 | −9.043 to 8.430 |
| QMA | 1 | 121 | 0.920 (0.871, 0.948) | 0.315 (0.268, 0.362) | 0.873 (0.743, 1.003) | −0.021 | −0.894 to 0.852 |
| QMA | 2 | 121 | 0.714 (0.462, 0.894) | 0.671 (0.383, 0.974) | 1.859 (1.061, 2.699) | 0.191 | −1.668 to 2.050 |
| QMA | 3 | 118 | 0.788 (0.671, 0.857) | 0.627 (0.508, 0.738) | 1.737 (1.408, 2.044) | −0.013 | −1.750 to 1.724 |
| SpineCAMP | 1 | 121 | 0.99979 (0.99966, 0.99988) | 0.016 (0.012, 0.020) | 0.045 (0.033, 0.056) | −0.006 | −0.052 to 0.039 |
| SpineCAMP | 2 | 121 | 0.99971 (0.99925, 0.99991) | 0.020 (0.011, 0.030) | 0.056 (0.030, 0.083) | 0.003 | −0.053 to 0.058 |
| SpineCAMP | 3 | 121 | 0.99977 (0.99961, 0.99986) | 0.017 (0.014, 0.021) | 0.048 (0.038, 0.057) | 0.007 | −0.041 to 0.055 |

Each row is one observer/image set; n is the number of paired levels. Paired differences = second − first reading. SEM = SD of paired differences / √2; RC = 1.96 × SD of paired differences. The final column is repeat bias ± RC. SpineCAMP rows describe software stability under image perturbation. CIs use 2,000 case-level bootstrap resamples. All linear measurements are in nominal millimeters, using the calibration and normalization described in Methods. ICC(A,1), two-way mixed-effects, absolute-agreement, single-measurement intraclass correlation coefficient; SEM, standard error of measurement; RC, repeatability coefficient; LoA, limits of agreement; DH, disc height.

**Table S1d.** Within-observer repeatability: Posterior DH change (mm)

| **Method** | **Reader/set** | **n** | **ICC(A,1) (95% CI)** | **SEM (95% CI)** | **RC (95% CI)** | **Repeat bias** | **Repeat difference 95% LoA** |
|---|---|---|---|---|---|---|---|
| Residents | 1 | 121 | 0.512 (0.338, 0.665) | 0.944 (0.748, 1.128) | 2.617 (2.074, 3.127) | −0.010 | −2.627 to 2.607 |
| Residents | 2 | 120 | 0.031 (0.009, 0.611) | 6.759 (0.887, 11.370) | 18.734 (2.460, 31.516) | 0.401 | −18.333 to 19.135 |
| Residents | 3 | 115 | 0.018 (−0.094, 0.385) | 2.443 (1.167, 3.498) | 6.771 (3.235, 9.695) | −0.229 | −7.001 to 6.542 |
| QMA | 1 | 121 | 0.908 (0.863, 0.933) | 0.300 (0.256, 0.333) | 0.831 (0.709, 0.922) | 0.059 | −0.772 to 0.890 |
| QMA | 2 | 121 | 0.837 (0.745, 0.897) | 0.391 (0.301, 0.466) | 1.084 (0.835, 1.291) | −0.023 | −1.107 to 1.061 |
| QMA | 3 | 118 | 0.629 (0.411, 0.767) | 0.663 (0.531, 0.780) | 1.837 (1.472, 2.163) | −0.052 | −1.888 to 1.785 |
| SpineCAMP | 1 | 121 | 0.99963 (0.99941, 0.99978) | 0.016 (0.012, 0.019) | 0.044 (0.034, 0.054) | 0.005 | −0.039 to 0.050 |
| SpineCAMP | 2 | 121 | 0.99967 (0.99942, 0.99982) | 0.016 (0.011, 0.019) | 0.043 (0.032, 0.053) | −0.003 | −0.046 to 0.040 |
| SpineCAMP | 3 | 121 | 0.99940 (0.99900, 0.99967) | 0.020 (0.015, 0.025) | 0.056 (0.040, 0.071) | −0.007 | −0.063 to 0.049 |

Each row is one observer/image set; n is the number of paired levels. Paired differences = second − first reading. SEM = SD of paired differences / √2; RC = 1.96 × SD of paired differences. The final column is repeat bias ± RC. SpineCAMP rows describe software stability under image perturbation. CIs use 2,000 case-level bootstrap resamples. All linear measurements are in nominal millimeters, using the calibration and normalization described in Methods. ICC(A,1), two-way mixed-effects, absolute-agreement, single-measurement intraclass correlation coefficient; SEM, standard error of measurement; RC, repeatability coefficient; MAE, mean absolute difference; LoA, limits of agreement; DH, disc height.

**Table S2a.** Agreement among observers/image sets: Rotation (°)

| **Method** | **Reading occasion** | **Complete levels** | **ICC(A,1) (95% CI)** |
|---|---|---|---|
| Residents | 1 | 117 | 0.509 (0.401, 0.606) |
| Residents | 2 | 117 | 0.485 (0.266, 0.627) |
| QMA | 1 | 121 | 0.939 (0.889, 0.966) |
| QMA | 2 | 117 | 0.925 (0.870, 0.963) |
| SpineCAMP | 1 | 121 | 0.99990 (0.99979, 0.99995) |
| SpineCAMP | 2 | 121 | 0.99993 (0.99986, 0.99997) |

Each calculation compares the three observers/image sets within one reading occasion. A complete level requires all three values for that occasion. For SpineCAMP, the calculation describes agreement across image sets. CIs use 2,000 case-level bootstrap resamples. All linear measurements are in nominal millimeters, using the calibration and normalization described in Methods. ICC(A,1), two-way mixed-effects, absolute-agreement, single-measurement intraclass correlation coefficient.

**Table S2b.** Agreement among observers/image sets: AP translation (mm)

| **Method** | **Reading occasion** | **Complete levels** | **ICC(A,1) (95% CI)** |
|---|---|---|---|
| Residents | 1 | 117 | 0.038 (−0.005, 0.147) |
| Residents | 2 | 117 | 0.031 (0.001, 0.299) |
| QMA | 1 | 121 | 0.649 (0.485, 0.770) |
| QMA | 2 | 117 | 0.688 (0.552, 0.798) |
| SpineCAMP | 1 | 121 | 0.99921 (0.99869, 0.99955) |
| SpineCAMP | 2 | 121 | 0.99942 (0.99875, 0.99974) |

Each calculation compares the three observers/image sets within one reading occasion. A complete level requires all three values for that occasion. For SpineCAMP, the calculation describes agreement across image sets. CIs use 2,000 case-level bootstrap resamples. All linear measurements are in nominal millimeters, using the calibration and normalization described in Methods. ICC(A,1), two-way mixed-effects, absolute-agreement, single-measurement intraclass correlation coefficient.

**Table S2c.** Agreement among observers/image sets: Anterior DH change (mm)

| **Method** | **Reading occasion** | **Complete levels** | **ICC(A,1) (95% CI)** |
|---|---|---|---|
| Residents | 1 | 117 | 0.115 (0.012, 0.286) |
| Residents | 2 | 117 | 0.141 (0.039, 0.408) |
| QMA | 1 | 121 | 0.736 (0.630, 0.816) |
| QMA | 2 | 117 | 0.749 (0.604, 0.850) |
| SpineCAMP | 1 | 121 | 0.99969 (0.99944, 0.99983) |
| SpineCAMP | 2 | 121 | 0.99973 (0.99953, 0.99986) |

Each calculation compares the three observers/image sets within one reading occasion. A complete level requires all three values for that occasion. For SpineCAMP, the calculation describes agreement across image sets. CIs use 2,000 case-level bootstrap resamples. All linear measurements are in nominal millimeters, using the calibration and normalization described in Methods. ICC(A,1), two-way mixed-effects, absolute-agreement, single-measurement intraclass correlation coefficient.

**Table S2d.** Agreement among observers/image sets: Posterior DH change (mm)

| **Method** | **Reading occasion** | **Complete levels** | **ICC(A,1) (95% CI)** |
|---|---|---|---|
| Residents | 1 | 117 | 0.118 (−0.016, 0.331) |
| Residents | 2 | 117 | 0.010 (−0.013, 0.622) |
| QMA | 1 | 121 | 0.731 (0.587, 0.827) |
| QMA | 2 | 117 | 0.705 (0.577, 0.799) |
| SpineCAMP | 1 | 121 | 0.99945 (0.99914, 0.99963) |
| SpineCAMP | 2 | 121 | 0.99947 (0.99910, 0.99969) |

Each calculation compares the three observers/image sets within one reading occasion. A complete level requires all three values for that occasion. For SpineCAMP, the calculation describes agreement across image sets. CIs use 2,000 case-level bootstrap resamples. All linear measurements are in nominal millimeters, using the calibration and normalization described in Methods. ICC(A,1), two-way mixed-effects, absolute-agreement, single-measurement intraclass correlation coefficient.

**Table S3a.**
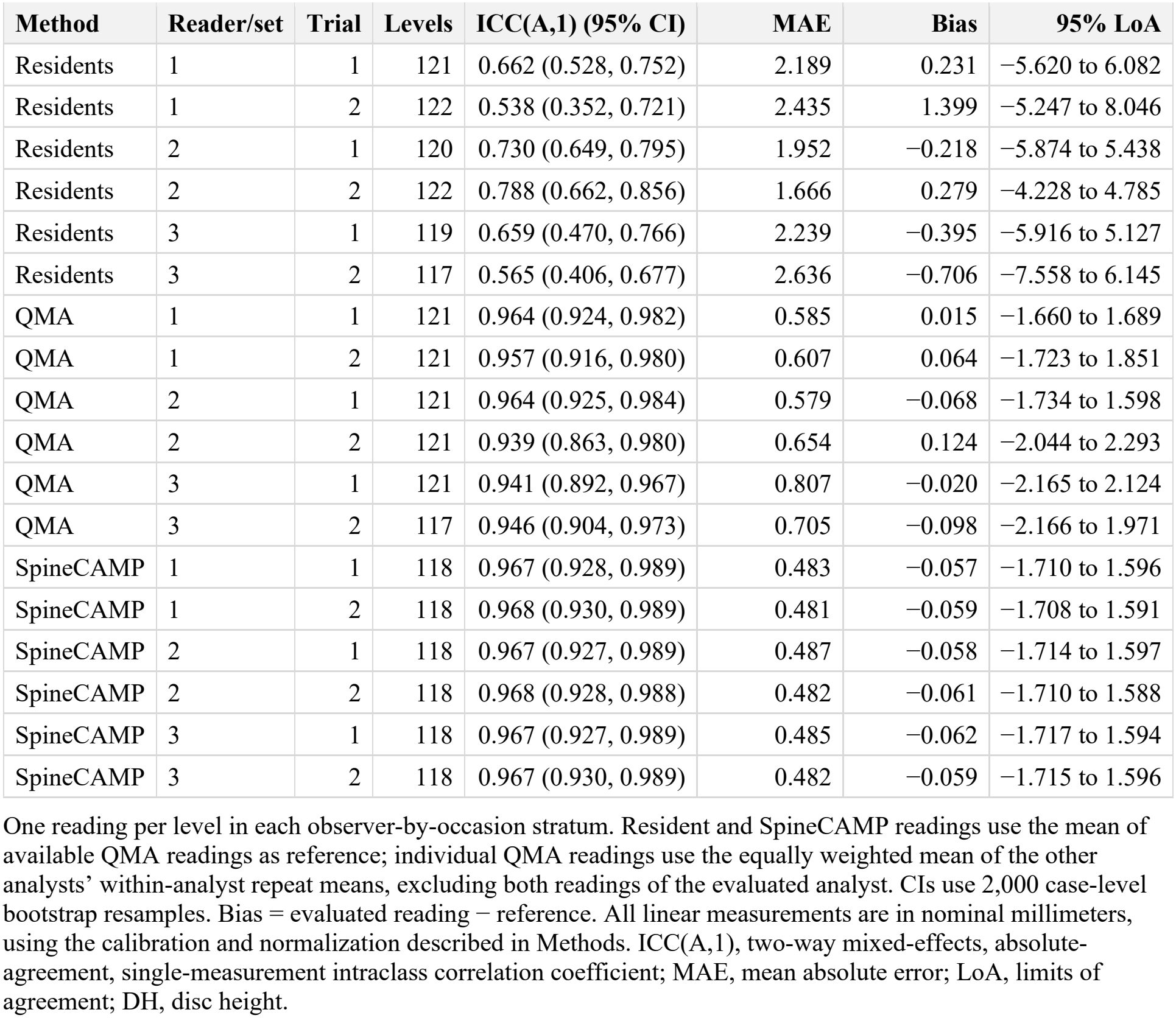
Individual-reading agreement with QMA: Rotation (°)

**Table S3b.** Individual-reading agreement with QMA: AP translation (mm)

| **Method** | **Reader/set** | **Trial** | **Levels** | **ICC(A,1) (95% CI)** | **MAE** | **Bias** | **95% LoA** |
|---|---|---|---|---|---|---|---|
| Residents | 1 | 1 | 121 | −0.012 (−0.038, 0.269) | 1.279 | 0.886 | −5.963 to 7.736 |
| Residents | 1 | 2 | 122 | 0.222 (−0.000, 0.439) | 0.835 | 0.426 | −1.620 to 2.471 |
| Residents | 2 | 1 | 120 | 0.026 (−0.055, 0.194) | 1.337 | 0.930 | −3.220 to 5.079 |
| Residents | 2 | 2 | 122 | −0.048 (−0.193, 0.151) | 1.210 | 0.658 | −2.537 to 3.852 |
| Residents | 3 | 1 | 119 | 0.045 (−0.028, 0.214) | 1.436 | 1.142 | −3.833 to 6.118 |
| Residents | 3 | 2 | 117 | 0.005 (−0.023, 0.349) | 1.443 | 0.938 | −7.980 to 9.857 |
| QMA | 1 | 1 | 121 | 0.832 (0.745, 0.883) | 0.340 | 0.038 | −0.802 to 0.877 |
| QMA | 1 | 2 | 121 | 0.783 (0.687, 0.864) | 0.389 | 0.023 | −1.016 to 1.061 |
| QMA | 2 | 1 | 121 | 0.708 (0.519, 0.847) | 0.420 | −0.170 | −1.298 to 0.957 |
| QMA | 2 | 2 | 121 | 0.715 (0.521, 0.845) | 0.386 | −0.141 | −1.262 to 0.980 |
| QMA | 3 | 1 | 121 | 0.671 (0.525, 0.807) | 0.423 | 0.096 | −1.154 to 1.346 |
| QMA | 3 | 2 | 117 | 0.736 (0.615, 0.836) | 0.403 | 0.167 | −0.912 to 1.246 |
| SpineCAMP | 1 | 1 | 118 | 0.874 (0.788, 0.917) | 0.256 | −0.161 | −0.756 to 0.435 |
| SpineCAMP | 1 | 2 | 118 | 0.875 (0.790, 0.920) | 0.256 | −0.163 | −0.758 to 0.433 |
| SpineCAMP | 2 | 1 | 118 | 0.872 (0.792, 0.919) | 0.256 | −0.163 | −0.765 to 0.440 |
| SpineCAMP | 2 | 2 | 118 | 0.874 (0.795, 0.919) | 0.255 | −0.162 | −0.760 to 0.436 |
| SpineCAMP | 3 | 1 | 118 | 0.871 (0.785, 0.917) | 0.259 | −0.164 | −0.771 to 0.442 |
| SpineCAMP | 3 | 2 | 118 | 0.874 (0.795, 0.919) | 0.255 | −0.163 | −0.761 to 0.435 |

One reading per level in each observer-by-occasion stratum. Resident and SpineCAMP readings use the mean of available QMA readings as reference; individual QMA readings use the equally weighted mean of the other analysts’ within-analyst repeat means, excluding both readings of the evaluated analyst. CIs use 2,000 case-level bootstrap resamples. Bias = evaluated reading − reference. All linear measurements are in nominal millimeters, using the calibration and normalization described in Methods. ICC(A,1), two-way mixed-effects, absolute-agreement, single-measurement intraclass correlation coefficient; MAE, mean absolute error; LoA, limits of agreement; DH, disc height.

**Table S3c.** Individual-reading agreement with QMA: Anterior DH change (mm)

| **Method** | **Reader/set** | **Trial** | **Levels** | **ICC(A,1) (95% CI)** | **MAE** | **Bias** | **95% LoA** |
|---|---|---|---|---|---|---|---|
| Residents | 1 | 1 | 121 | 0.442 (0.262, 0.591) | 1.141 | 0.252 | −2.700 to 3.205 |
| Residents | 1 | 2 | 122 | 0.373 (0.197, 0.582) | 1.120 | 0.209 | −3.144 to 3.562 |
| Residents | 2 | 1 | 120 | 0.254 (0.109, 0.665) | 1.202 | 0.326 | −4.874 to 5.526 |
| Residents | 2 | 2 | 122 | 0.577 (0.430, 0.689) | 1.020 | 0.130 | −2.424 to 2.684 |
| Residents | 3 | 1 | 119 | 0.158 (0.022, 0.316) | 1.890 | 0.893 | −4.628 to 6.413 |
| Residents | 3 | 2 | 117 | 0.072 (−0.031, 0.443) | 1.711 | 0.599 | −6.631 to 7.829 |
| QMA | 1 | 1 | 121 | 0.830 (0.696, 0.912) | 0.484 | −0.267 | −1.506 to 0.972 |
| QMA | 1 | 2 | 121 | 0.853 (0.767, 0.904) | 0.463 | −0.288 | −1.363 to 0.787 |
| QMA | 2 | 1 | 121 | 0.844 (0.758, 0.898) | 0.475 | −0.174 | −1.415 to 1.067 |
| QMA | 2 | 2 | 121 | 0.796 (0.600, 0.933) | 0.456 | 0.017 | −1.524 to 1.558 |
| QMA | 3 | 1 | 121 | 0.756 (0.663, 0.832) | 0.626 | 0.372 | −1.146 to 1.890 |
| QMA | 3 | 2 | 117 | 0.784 (0.676, 0.846) | 0.647 | 0.333 | −1.174 to 1.841 |
| SpineCAMP | 1 | 1 | 118 | 0.907 (0.846, 0.947) | 0.353 | −0.039 | −1.026 to 0.949 |
| SpineCAMP | 1 | 2 | 118 | 0.907 (0.844, 0.945) | 0.351 | −0.045 | −1.029 to 0.939 |
| SpineCAMP | 2 | 1 | 118 | 0.906 (0.841, 0.945) | 0.355 | −0.040 | −1.032 to 0.951 |
| SpineCAMP | 2 | 2 | 118 | 0.907 (0.838, 0.947) | 0.351 | −0.037 | −1.019 to 0.945 |
| SpineCAMP | 3 | 1 | 118 | 0.905 (0.840, 0.945) | 0.354 | −0.043 | −1.036 to 0.951 |
| SpineCAMP | 3 | 2 | 118 | 0.905 (0.842, 0.944) | 0.356 | −0.036 | −1.034 to 0.963 |

One reading per level in each observer-by-occasion stratum. Resident and SpineCAMP readings use the mean of available QMA readings as reference; individual QMA readings use the equally weighted mean of the other analysts’ within-analyst repeat means, excluding both readings of the evaluated analyst. CIs use 2,000 case-level bootstrap resamples. Bias = evaluated reading − reference. All linear measurements are in nominal millimeters, using the calibration and normalization described in Methods. ICC(A,1), two-way mixed-effects, absolute-agreement, single-measurement intraclass correlation coefficient; MAE, mean absolute error; LoA, limits of agreement; DH, disc height.

**Table S3d.** Individual-reading agreement with QMA: Posterior DH change (mm).

| **Method** | **Reader/set** | **Trial** | **Levels** | **ICC(A,1) (95% CI)** | **MAE** | **Bias** | **95% LoA** |
|---|---|---|---|---|---|---|---|
| Residents | 1 | 1 | 121 | 0.364 (0.170, 0.593) | 0.968 | 0.403 | −2.224 to 3.031 |
| Residents | 1 | 2 | 122 | 0.553 (0.367, 0.675) | 0.858 | 0.382 | −1.636 to 2.400 |
| Residents | 2 | 1 | 120 | 0.139 (0.035, 0.533) | 1.313 | 0.576 | −5.084 to 6.237 |
| Residents | 2 | 2 | 122 | 0.022 (0.012, 0.643) | 1.649 | 0.967 | −16.901 to 18.834 |
| Residents | 3 | 1 | 119 | 0.115 (−0.033, 0.434) | 1.282 | 0.408 | −4.191 to 5.006 |
| Residents | 3 | 2 | 117 | 0.163 (0.012, 0.617) | 1.130 | 0.180 | −4.758 to 5.117 |
| QMA | 1 | 1 | 121 | 0.834 (0.732, 0.901) | 0.385 | 0.133 | −0.869 to 1.135 |
| QMA | 1 | 2 | 121 | 0.828 (0.740, 0.891) | 0.413 | 0.191 | −0.851 to 1.233 |
| QMA | 2 | 1 | 121 | 0.830 (0.740, 0.893) | 0.404 | 0.026 | −1.035 to 1.088 |
| QMA | 2 | 2 | 121 | 0.871 (0.773, 0.923) | 0.361 | 0.003 | −0.917 to 0.924 |
| QMA | 3 | 1 | 121 | 0.737 (0.580, 0.833) | 0.535 | −0.158 | −1.495 to 1.180 |
| QMA | 3 | 2 | 117 | 0.653 (0.486, 0.776) | 0.613 | −0.201 | −1.761 to 1.359 |
| SpineCAMP | 1 | 1 | 118 | 0.831 (0.739, 0.880) | 0.386 | −0.254 | −1.178 to 0.669 |
| SpineCAMP | 1 | 2 | 118 | 0.832 (0.735, 0.884) | 0.384 | −0.250 | −1.176 to 0.677 |
| SpineCAMP | 2 | 1 | 118 | 0.833 (0.745, 0.884) | 0.384 | −0.255 | −1.173 to 0.664 |
| SpineCAMP | 2 | 2 | 118 | 0.835 (0.746, 0.882) | 0.382 | −0.259 | −1.165 to 0.648 |
| SpineCAMP | 3 | 1 | 118 | 0.830 (0.738, 0.884) | 0.383 | −0.252 | −1.179 to 0.674 |
| SpineCAMP | 3 | 2 | 118 | 0.833 (0.738, 0.884) | 0.384 | −0.260 | −1.174 to 0.654 |

One reading per level in each observer-by-occasion stratum. Resident and SpineCAMP readings use the mean of available QMA readings as reference; individual QMA readings use the equally weighted mean of the other analysts’ within-analyst repeat means, excluding both readings of the evaluated analyst. CIs use 2,000 case-level bootstrap resamples. Bias = evaluated reading − reference. All linear measurements are in nominal millimeters, using the calibration and normalization described in Methods. ICC(A,1), two-way mixed-effects, absolute-agreement, single-measurement intraclass correlation coefficient; MAE, mean absolute error; LoA, limits of agreement; DH, disc height.

**Table S4.**
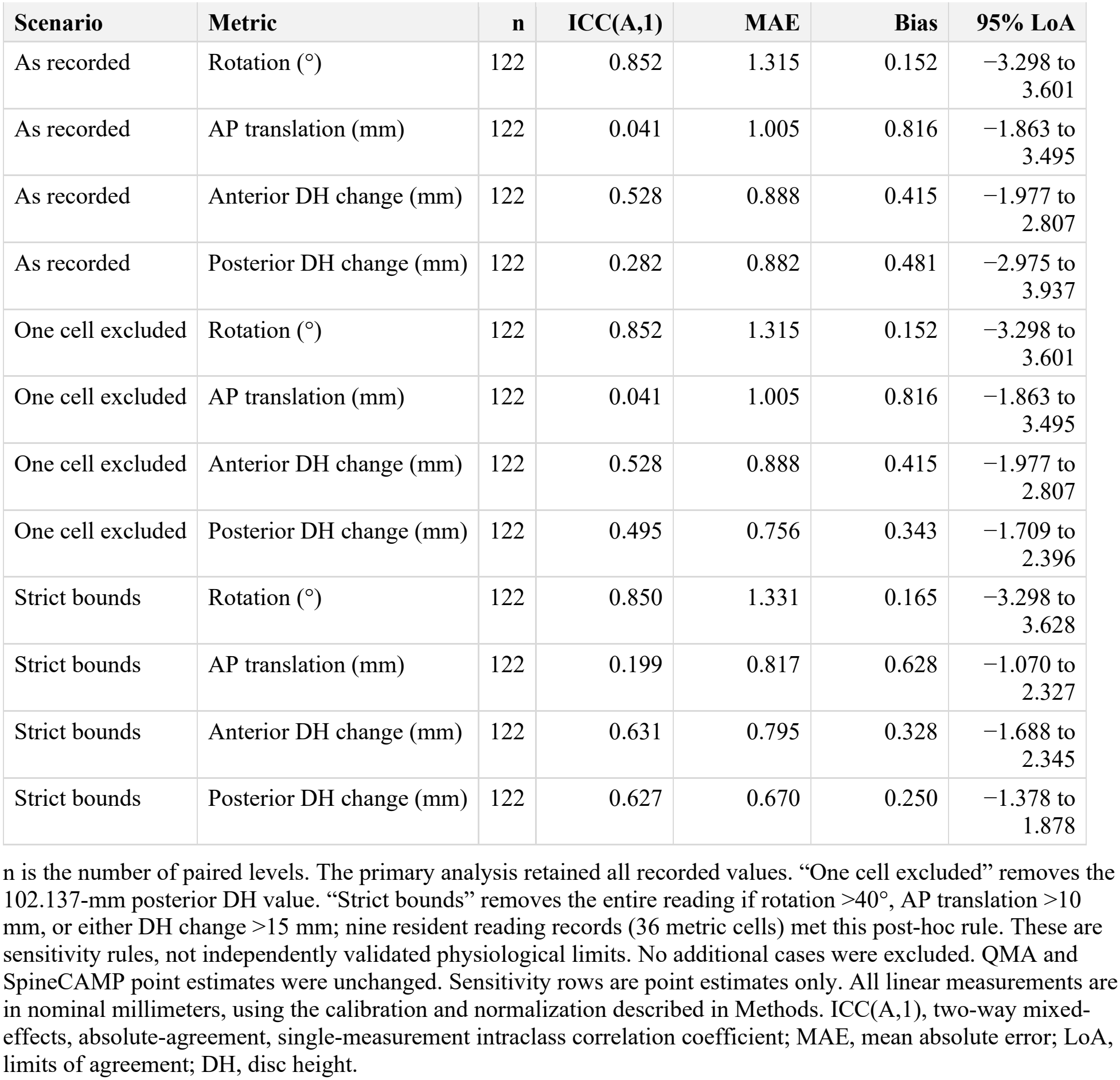
Resident level-mean agreement under alternative data-handling scenarios.

| **Scenario** | **Metric** | **n** | **ICC(A,1)** | **MAE** | **Bias** | **95% LoA** |
|---|---|---|---|---|---|---|
| As recorded | Rotation (°) | 122 | 0.852 | 1.315 | 0.152 | −3.298 to 3.601 |
| As recorded | AP translation (mm) | 122 | 0.041 | 1.005 | 0.816 | −1.863 to 3.495 |
| As recorded | Anterior DH change (mm) | 122 | 0.528 | 0.888 | 0.415 | −1.977 to 2.807 |
| As recorded | Posterior DH change (mm) | 122 | 0.282 | 0.882 | 0.481 | −2.975 to 3.937 |
| One cell excluded | Rotation (°) | 122 | 0.852 | 1.315 | 0.152 | −3.298 to 3.601 |
| One cell excluded | AP translation (mm) | 122 | 0.041 | 1.005 | 0.816 | −1.863 to 3.495 |
| One cell excluded | Anterior DH change (mm) | 122 | 0.528 | 0.888 | 0.415 | −1.977 to 2.807 |
| One cell excluded | Posterior DH change (mm) | 122 | 0.495 | 0.756 | 0.343 | −1.709 to 2.396 |
| Strict bounds | Rotation (°) | 122 | 0.850 | 1.331 | 0.165 | −3.298 to 3.628 |
| Strict bounds | AP translation (mm) | 122 | 0.199 | 0.817 | 0.628 | −1.070 to 2.327 |
| Strict bounds | Anterior DH change (mm) | 122 | 0.631 | 0.795 | 0.328 | −1.688 to 2.345 |
| Strict bounds | Posterior DH change (mm) | 122 | 0.627 | 0.670 | 0.250 | −1.378 to 1.878 |

n is the number of paired levels. The primary analysis retained all recorded values. “One cell excluded” removes the 102.137-mm posterior DH value. “Strict bounds” removes the entire reading if rotation >40°, AP translation >10 mm, or either DH change >15 mm; nine resident reading records (36 metric cells) met this post-hoc rule. These are sensitivity rules, not independently validated physiological limits. No additional cases were excluded. QMA and SpineCAMP point estimates were unchanged. Sensitivity rows are point estimates only. All linear measurements are in nominal millimeters, using the calibration and normalization described in Methods. ICC(A,1), two-way mixed-effects, absolute-agreement, single-measurement intraclass correlation coefficient; MAE, mean absolute error; LoA, limits of agreement; DH, disc height.

## Notes

### Author Declarations

The Dartmouth Health Institutional Review Board determined that the analysis was not research involving human subjects as defined by DHHS and FDA regulations (STUDY02002770, February 11, 2025)

